# Catatonia in Hospitalized Youth With and Without Neurodevelopmental Conditions: A Multisite Study

**DOI:** 10.64898/2026.12.22.26371266

**Authors:** Joshua R. Smith, Khyati Brahmbhatt, James Luccarelli, Isaac Baldwin, Stephanie A. Lichtor, Alba Pergjika, Ewa D. Bieber, Jinyuan Liu, Jacqueline A. Clauss, Neera Ghaziuddin, H. Yavuz Ince, George Taylor, Anastasia M. Klott, Beau Carubia, Maalobeeka Gangopadhyay, Darin F. Quach, Timothy E. Spiegel, Sigita Plioplys

## Abstract

**Objective:** Catatonia is increasingly diagnosed in youth with neurodevelopmental conditions (NDC), but whether its presentation and treatment response differ from youth without NDC is unclear. We examined whether clinical improvement at discharge, catatonia signs, and hospital course differed by NDC status.

**Method:** This retrospective cohort study included patients aged ≤18 years hospitalized with catatonia at 8 US academic medical centers (2018–2024). NDC comprised documented autism, intellectual disability, or a qualifying genetic or syndromic diagnosis. The primary outcome was discharge Clinical Global Impressions–Improvement (CGI-I) score, analyzed with ordinal logistic regression adjusted for age, sex, evaluation year, and institution. Secondary outcomes were length of stay, peak benzodiazepine dose, electroconvulsive therapy (ECT) receipt, and discharge catatonia severity.

**Results:** Of 469 patients, 191 (40.7%) had an NDC. Most were rated much or very much improved at discharge (85.9% with NDC vs 84.8% without), and improvement did not differ (adjusted odds ratio, 0.73; 95% CI, 0.50–1.07). Peak benzodiazepine dose and ECT receipt also did not differ. Patients with NDC more often presented with impulsivity (46.3% vs 28.5%; q = .008) and combativeness (32.2% vs 14.6%; q = .003). Median length of stay was shorter with NDC (10 vs 17 days; adjusted mean ratio, 0.72; 95% CI, 0.56–0.92), but this difference attenuated after excluding 3 institutions.

**Conclusion:** Youth with catatonia and NDC more often presented with impulsivity and combativeness but improved during hospitalization at similar rates. New aggression or impulsivity in a child with NDC warrants evaluation for catatonia rather than attribution to the developmental condition.

## Introduction

Catatonia is a neuropsychiatric syndrome that occurs across the lifespan and is characterized by psychomotor disturbance, affective dysregulation, characteristic examination findings, and possible autonomic dysfunction.^1–5^ Some patients with catatonia may require emergency evaluation and inpatient care due to poor intake of food and water causing dehydration or significant weight loss, intractable aggression and hyperactivity, and autonomic instability.^6–8^ Increasing awareness of catatonia has led to improved recognition of catatonia in children including those with autism and other neurodevelopmental conditions.^9–12^ Recent single-center studies have reported increasing numbers of pediatric catatonia diagnoses, although changes in recognition and ascertainment may contribute to these trends.^13,14^ A prospective follow-up study also associated adolescent catatonia with substantial morbidity and mortality.^15^ If identified early in its course, pediatric catatonia often responds rapidly to pharmacotherapy and/or electroconvulsive therapy (ECT),^16,17^ making prompt diagnosis and treatment key to improving outcomes in children.

Children with catatonia often first come to the attention of healthcare providers in acute care pediatric settings including the emergency department and inpatient hospital floors. Expert consensus guidelines are now available to guide diagnostic care in the acute care setting.^10,18,19^ Thus, the identification and treatment of catatonia in acute care pediatric settings presents a unique opportunity for early identification and intervention to effect improvement in clinical outcomes.^20–22^ However, diagnosis can remain difficult as symptoms such as negativism, urinary incontinence, hyperactivity, and others may be falsely attributed to volitional behaviors.^23,24^ Catatonia in patients with neurodevelopmental conditions (NDC) is particularly difficult to diagnose due to diagnostic overshadowing, the higher prevalence of co-occurring intellectual disability, heterogeneity of neurodevelopmental disorders, and hyperkinetic and aggressive features including self-injury.^4,18,25,26^ Furthermore, while patients with catatonia and NDC may benefit from psychotropic medications and ECT, ^23,24^ there is preliminary evidence that they may have less robust clinical improvement.^18^

Data on catatonia presentation, treatment, hospitalization, and discharge outcomes across neurodevelopmental groups remain limited. A previous two-center study of 165 pediatric catatonia patients suggested differences in hospitalization duration and clinical improvement between catatonia patients with and without neurodevelopmental disorders, but the sample size was limited and broader multisite evaluation has been lacking.^18^ We conducted a retrospective cohort study across eight academic medical centers comparing children and adolescents hospitalized with catatonia with and without an NDC. The primary objective was to determine whether clinical improvement at discharge, measured by the Clinical Global Impressions– Improvement (CGI-I) scale,^27^ differed between patients with and without a study-defined NDC. We also compared recorded catatonia signs, hospital length of stay, peak benzodiazepine dose, ECT receipt, and discharge catatonia severity.

## METHODS

### Study Design and Participants

We conducted a retrospective cohort study of children and adolescents with catatonia hospitalized in either medical or psychiatric hospitals across eight academic medical centers in the United States of America between January 1, 2018, and January 1, 2025. This study is reported in accordance with the Strengthening the Reporting of Observational Studies in Epidemiology guideline for cohort studies.^28^ The study was coordinated through the Catatonia Work Group of the American Academy of Child and Adolescent Psychiatry Physically Ill Child Committee. Institutional Review Board approval or exemption was obtained at each participating institution. Vanderbilt University Medical Center (VUMC) coordinated data aggregation and analysis without serving as a centralized institutional review board (Supplemental Methods). Data Use Agreements were completed between each participating academic institution and VUMC before transfer of deidentified data. Patients contributed by VUMC, Massachusetts General Hospital, and Boston Children’s Hospital were included in previously published studies of pediatric catatonia,^4,13,14,18^ and some patients contributed by the University of Michigan are included in separate single-institution studies in preparation. The present analysis addresses different questions, and a post hoc sensitivity analysis excluding the three institutions with previously published patients is described below.

Patients were identified through retrospective review of health-system records. Eligible patients were 18 years or younger at admission to the index hospitalization and had catatonia documented during that hospitalization in a psychiatric consultation note or medical-team discharge summary. Patients admitted at age 18 remained eligible if they turned 19 before discharge. The index hospitalization was the first recorded inpatient hospitalization for catatonia within the participating health system during the study period. Transfers between medical and psychiatric units during a continuous admission were treated as part of the same hospitalization. Patients transferred from an outside hospital were eligible only if they had been admitted as inpatients at the referring hospital and records from that admission were available for review.

Patients were excluded if catatonia had been diagnosed in the outpatient setting before the qualifying admission, if the encounter did not result in an inpatient admission, or if the hospitalization was not completed by January 1, 2025. Study size was determined by the number of eligible patients identified by participating institutions. Aggregate screening and exclusion counts were not available across all sites. Institutional contributions are reported in Supplemental Table S1.

### Data Collection and Neurodevelopmental Classification

Investigators used a standardized datasheet and common variable definitions to extract demographic and clinical characteristics, catatonia assessments, treatments, hospital course, and discharge disposition. Investigators met every two weeks during data collection for consensus regarding case identification, extraction, and coding. Recorded race and ethnicity were summarized descriptively.

Site datasets were harmonized using Python workflows that standardized variable names, coding, and missing-value formats while preserving the original values. Quality checks identified duplicate records, out-of-range values, and internal inconsistencies. The coordinating investigator reviewed unresolved discrepancies against available source records, and the investigative team reviewed consequential classifications and exclusions.

The primary exposure was a study-defined NDC, comprising documented autism spectrum disorder, intellectual disability, or a qualifying genetic or syndromic diagnosis^29,30^ identified through clinician-reviewed medical records using a diagnostic crosswalk. The Supplemental Methods list diagnoses that qualified and those that did not independently meet the primary definition of neurodevelopmental conditions. A sensitivity analysis used a broader classification based on the neurodevelopmental-disorder field recorded by each site (n = 244), which included developmental diagnoses outside the primary definition (Supplemental Methods). Separately, each patient’s primary discharge diagnosis (for example, mood disorder or autoimmune encephalitis) was grouped into diagnostic categories for description; these were not NDC diagnoses and were not interpreted as the cause of catatonia (Supplemental Table S2).

### Outcomes and Catatonia Measures

The primary outcome was clinical improvement at discharge, measured using the CGI-I.^27^ One investigator at each site retrospectively reviewed the hospitalization record and rated change from presentation at admission to discharge. Scores ranged from 1 (very much improved) to 7 (very much worse). Scores of 1 and 2 were combined only for the descriptive summary of patients rated much or very much improved; the ordinal model used the ratings without combining these categories. Death was reported separately and was not assigned a CGI-I score.

Catatonia severity was described using graded Bush-Francis Catatonia Rating Scale (BFCRS) totals.^31^ The BFCRS is a clinician-rated instrument comprising a 23-item severity scale, with high inter-rater reliability and agreement with clinical catatonia diagnoses.^31^ While it has not been validated specifically in pediatric or autistic populations,^20,21^ it remains the most widely used catatonia rating scale across ages and developmental profiles.^1,2^ Binary item endorsements were not converted to graded totals. For individual-sign analyses, a graded item score of at least 1 or an interpretable binary rating of “present” counted as sign presence. Only patients with an interpretable rating for a given sign contributed to that sign’s denominator. BFCRS items were grouped into increased, abnormal, and decreased psychomotor behavior domains using the item assignments in Panel 1A of Walther and colleagues,^32^ with autonomic abnormality analyzed separately. For each patient, the domain score was the percentage of items in that domain recorded as present. A score was calculated only when every item in that domain had an interpretable rating. These groupings were descriptive and did not define catatonia subtypes. Item assignments are listed in Supplemental Table S3.

Secondary outcomes were combined index-hospitalization length of stay (LOS), peak 24-hour benzodiazepine dose, ECT receipt (binary yes/no) during the index hospitalization, and BFCRS score at discharge. Combined LOS was considered complete only when durations were available for all documented medical and psychiatric inpatient components. For analysis, benzodiazepine doses were standardized to approximate lorazepam equivalents using the following conversion factors per 1 mg of lorazepam: 0.5 mg of clonazepam, 5 mg of diazepam, or 10 mg of clobazam.^33,34^ ECT indication was summarized descriptively; receipt was the modeled outcome. Additional treatment, hospital-course, discharge, and readmission measures are reported in Supplemental Table S4.

### Statistical Analysis

#### Primary outcome

We asked whether clinical improvement at discharge differed between patients with and without NDC. Because the CGI-I categories are ordered, we used ordinal logistic regression to compare the distribution of ratings without combining categories. An odds ratio greater than 1 indicates greater odds of a more favorable rating via CGI-I among patients with NDC. Models adjusted for age, recorded sex, evaluation year, and institution; year and institution were entered as categorical terms.

#### Secondary outcomes

We compared length of stay and peak benzodiazepine dose using gamma regression with a log link to handle positive and right-skewed outcome values. The models estimate ratios of adjusted means. We used Firth logistic regression because the rarity of ECT receipt produced unstable estimates in conventional logistic regression.^35^ We used linear regression for discharge BFCRS among patients with eligible index and discharge totals. All secondary models adjusted for age, recorded sex, categorical evaluation year, and institution; the discharge BFCRS model additionally adjusted for index BFCRS. Holm correction was applied across the four secondary outcomes, separately from the primary CGI-I analysis. The reported confidence intervals were not adjusted for multiplicity. Within-group change in BFCRS was tested with Wilcoxon signed-rank tests. Patients with and without index BFCRS totals were compared using Fisher exact, Mann–Whitney, and χ² tests.

#### Recorded catatonia signs

We compared the prevalence of each recorded BFCRS sign using two-sided Fisher exact tests and pointwise Newcombe 95% confidence intervals for prevalence differences. We used the Benjamini–Hochberg procedure to adjust *p* values across the 23 signs. We compared domain-score distributions using two-sided Mann–Whitney tests, reported rank-biserial effect sizes, and applied Holm correction across the three domains. Analyses used available data without imputation; denominators varied according to the measures and covariates required for each analysis (Supplemental Table S1). Multiplicity correction was matched to the size and purpose of each comparison family: Holm correction, which controls the family-wise error rate, was used for small prespecified families (the four secondary outcomes and three psychomotor domains), whereas the Benjamini–Hochberg procedure, which controls the false discovery rate, was used for the 23 exploratory item-level comparisons.

#### Sensitivity analyses

For discharge CGI-I and LOS, we compared models with and without index BFCRS in the same subset of patients with eligible graded index totals. This distinguished the effect of restricting the sample from the effect of adjusting for measured severity. Other analyses examined alternative NDC definitions, exclusion of confirmed co-occurring delirium, omission of individual institutions, and exclusion of an influential peak-dose observation, as applicable. Because patients from three institutions (VUMC, Massachusetts General Hospital, and Boston Children’s Hospital) were included in prior publications,^4,13,14,18^ we refitted the CGI-I and LOS models after excluding these institutions to assess whether estimates depended on previously reported patients. This was an institution-level exclusion, not patient-level deduplication (Supplemental Tables S5 and S6).

## RESULTS

### Cohort Characteristics

Of 469 patients hospitalized with catatonia across eight institutions, 191 (40.7%) met the study definition for NDC and 278 (59.3%) did not; specific NDC diagnoses are shown in Table 1. The median age at admission was 15 years in both groups (range, 1–18 years). Index BFCRS total scores were available for 156 patients (81.7%) with NDC and 218 (78.4%) without NDC; median index scores were 17.0 (IQR, 12.0–21.2) and 14.0 (IQR, 10.0–18.0) respectively (Table 1). Patients with and without an index BFCRS total score were similar in NDC status (41.7% vs 36.8%), sex (44.9% vs 53.7% female), and age (median, 15 years in both). BFCRS availability varied by institution from 45.0% to 100% (Supplemental Table S1) reflecting the differences in site documentation practices. Recorded primary discharge diagnoses are presented in Supplemental Table S2.

**Table 1.**
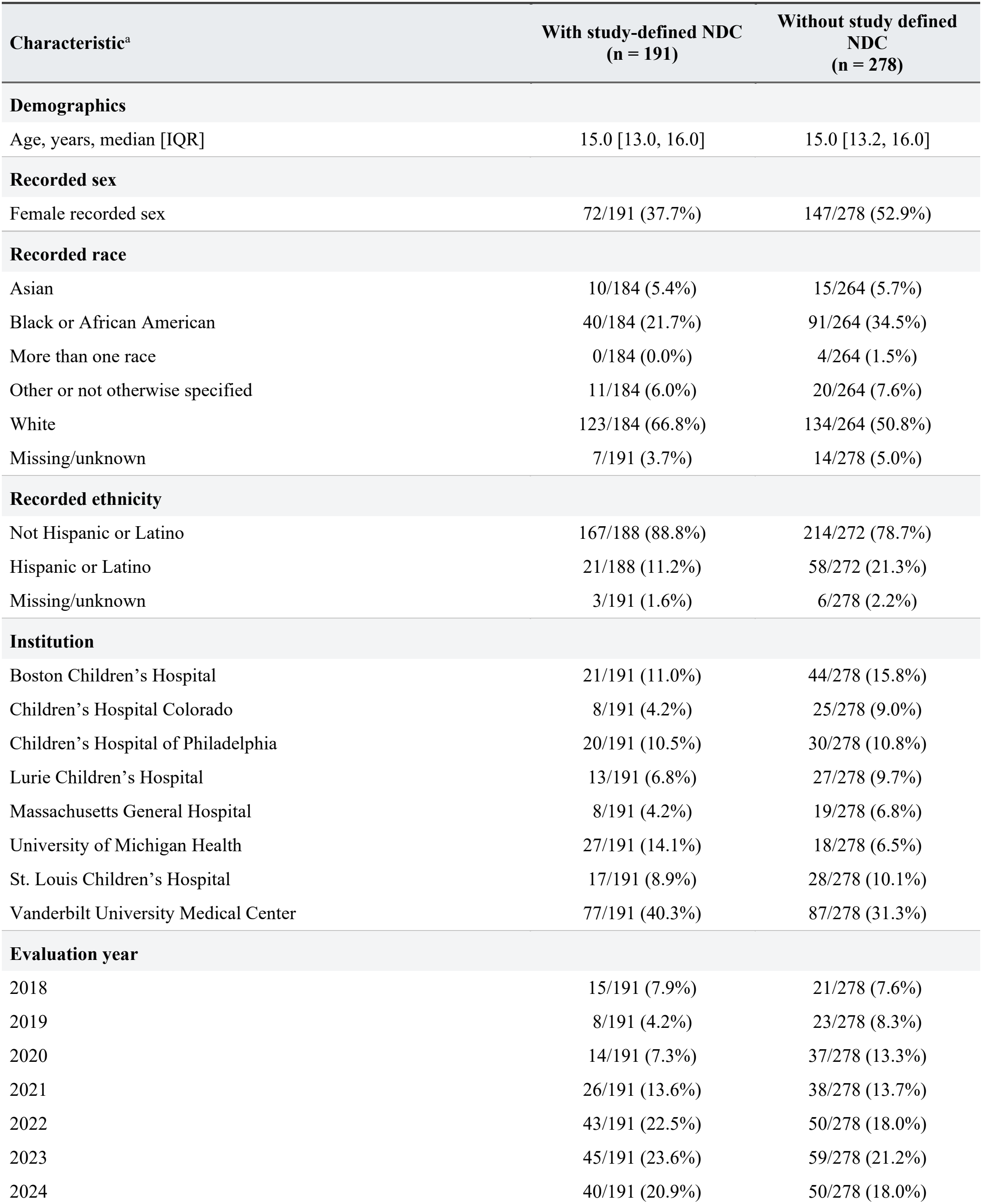
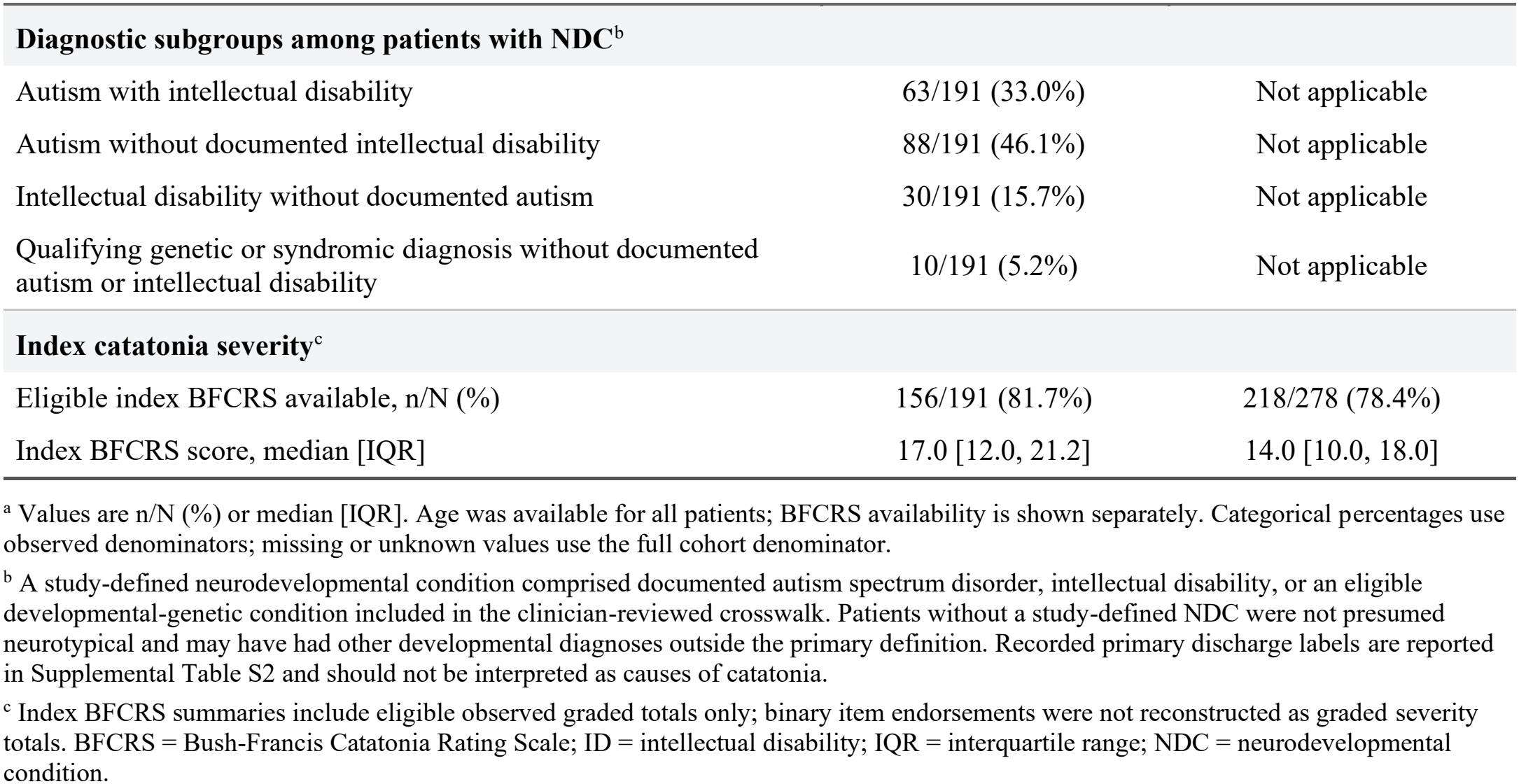
Cohort characteristics by neurodevelopmental condition status.

### Clinical Improvement at Discharge

Discharge CGI-I ratings were available for 468 patients; the patient who died during hospitalization was not assigned a score. Of these, 399 (85.3%) were rated much or very much improved: 164 of 191 (85.9%) with NDC and 235 of 277 (84.8%) without NDC (Table 2; Figure 1A). In the primary ordinal analysis, CGI-I ratings did not differ significantly between groups (adjusted odds ratio, 0.73; 95% CI, 0.50–1.07; *p* = .103; Table 3). Sensitivity analyses and threshold-specific diagnostics are reported in Supplemental Table S5.

**Figure 1.**
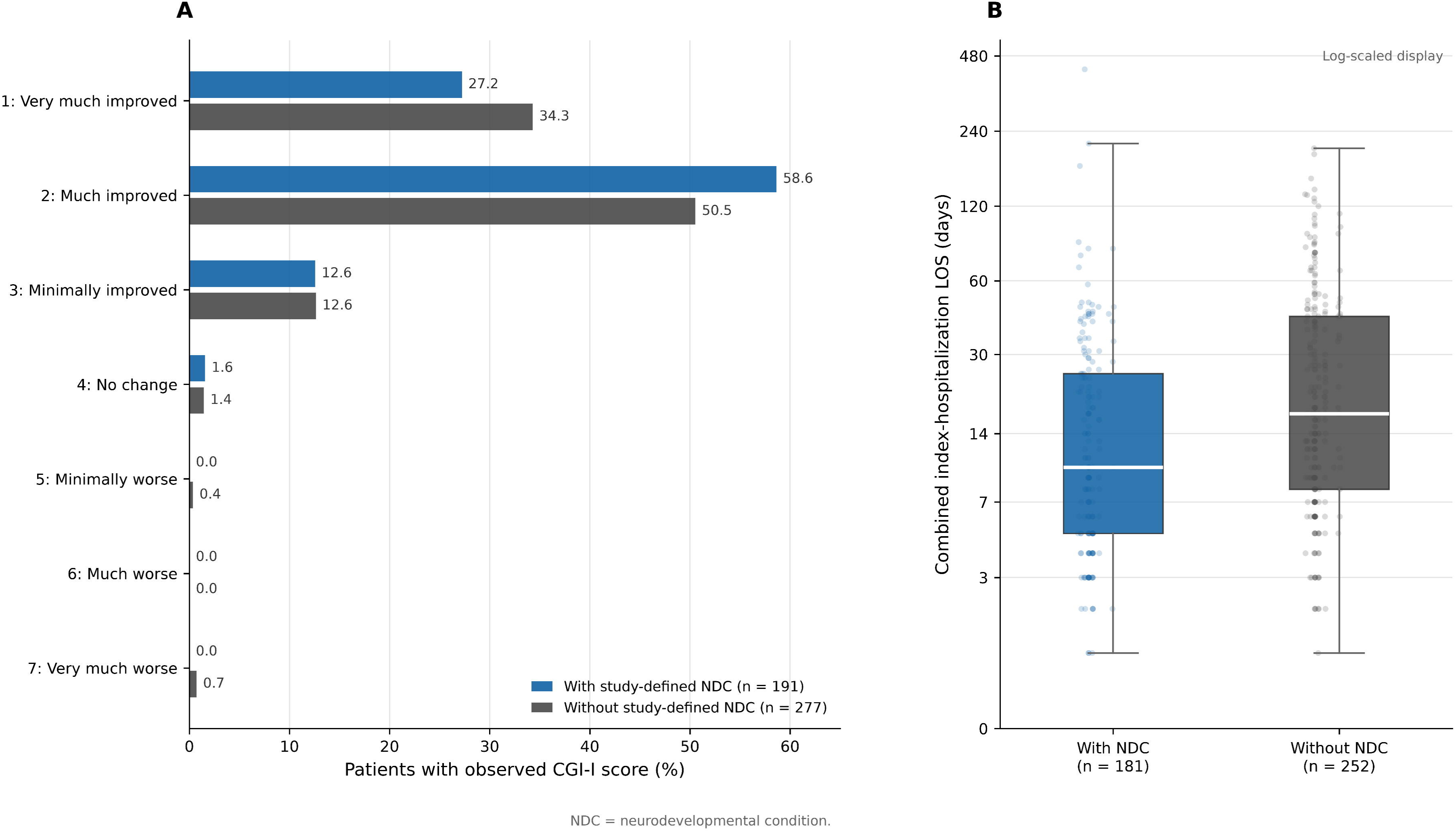
Clinical improvement at discharge and duration of the index hospitalization by neurodevelopmental condition status. **A**, Distribution of observed discharge Clinical Global Impressions–Improvement (CGI-I) ratings among 191 patients with a study-defined neurodevelopmental condition (NDC) and 277 without. Lower scores indicate greater improvement. **B**, Combined length of stay among patients with complete data: 181 with NDC and 252 without. Boxes show medians and interquartile ranges, and points represent individual patients. Boxplots were calculated on the log(1 + days) scale, with axis labels shown in days. Whiskers extend to the most extreme observations within 1.5 interquartile ranges of the corresponding quartiles on the transformed scale. Adjusted comparisons are reported in Table 3.

**Table 2.** Treatment, hospital course, and recorded outcomes.

|  | **With study-defined NDC<br>(n = 191)** | **Without study-defined NDC<br>(n = 278)** |
|---|---|---|
| **Catatonia-directed treatment** |  |  |
| Benzodiazepine use | 191/191 (100.0%) | 274/278 (98.6%) |
| Antipsychotic initiation | 45/191 (23.6%) | 104/278 (37.4%) |
| Medication classes across hospitalization<sup>a</sup> | 1.0 [1.0, 2.0]; n = 172 | 1.0 [1.0, 2.0]; n = 248 |
| Peak 24-hour dose, lorazepam equivalents, mg<sup>a</sup> | 6.0 [3.4, 9.2]; n = 184 | 6.0 [3.0, 12.0]; n = 274 |
| Discharge dose, lorazepam equivalents, mg<sup>a</sup> | 4.0 [2.0, 8.0]; n = 186 | 3.0 [1.5, 8.0]; n = 273 |
| ECT indicated | 29/190 (15.3%) | 42/278 (15.1%) |
| ECT received | 22/191 (11.5%) | 24/278 (8.6%) |
| **Hospitalization settings and duration** |  |  |
| Medical hospitalization | 174/191 (91.1%) | 253/278 (91.0%) |
| Psychiatric hospitalization | 58/191 (30.4%) | 131/278 (47.1%) |
| PICU admission | 11/191 (5.8%) | 21/278 (7.6%) |
| Medical-to-psychiatric transfer | 45/190 (23.7%) | 98/276 (35.5%) |
| Complete combined LOS, days<sup>b</sup> | 10.0 [5.0, 25.0]; n = 181 | 17.0 [8.0, 43.0]; n = 252 |
| **Discharge improvement: retrospectively assigned CGI-I**<sup>c</sup> |  |  |
| 1: Very much improved | 52/191 (27.2%) | 95/277 (34.3%) |
| 2: Much improved | 112/191 (58.6%) | 140/277 (50.5%) |
| 3: Minimally improved | 24/191 (12.6%) | 35/277 (12.6%) |
| 4: No change | 3/191 (1.6%) | 4/277 (1.4%) |
| 5: Minimally worse | 0/191 (0.0%) | 1/277 (0.4%) |
| 6: Much worse | 0/191 (0.0%) | 0/277 (0.0%) |
| 7: Very much worse | 0/191 (0.0%) | 2/277 (0.7%) |
| **Other recorded outcomes** |  |  |
| Discharge BFCRS, available observations<sup>d</sup> | 4.0 [2.0, 7.5]; n = 111 | 1.0 [0.0, 4.0]; n = 143 |
| BFCRS change, discharge minus index<sup>d</sup> | −12.0 [−18.0, −7.0]; n = 105 | −11.0 [−15.0, −6.8]; n = 132 |
| Recorded catatonia readmission<sup>e</sup> | 57/190 (30.0%) | 59/277 (21.3%) |
| Death during index hospitalization | 0/191 (0.0%) | 1/278 (0.4%) |

<sup>a</sup> Medication-class counts describe recorded use across the hospitalization and do not represent maximum concurrent polypharmacy. Six records with unresolved peak/discharge-dose inconsistencies were excluded from dose summaries only.
<sup>b</sup> Combined length of stay required interpretable durations for all documented medical and psychiatric inpatient components.
<sup>c</sup> Values are n/N (%) or median [IQR], with observed n shown for continuous measures. CGI-I compares discharge with the index catatonia presentation and was assigned retrospectively by one investigator at each institution.
<sup>d</sup> Discharge BFCRS and within-patient BFCRS-change summaries use different available subsets.
<sup>e</sup> Readmission refers to a recorded catatonia readmission within the original health system during the study period; follow-up duration was not standardized. Additional medication and discharge-disposition findings are reported in Supplemental Table S4.
BFCRS = Bush-Francis Catatonia Rating Scale; CGI-I = Clinical Global Impressions-Improvement; ECT = electroconvulsive therapy; IQR = interquartile range; LOS = length of stay; NDC = neurodevelopmental condition; PICU = pediatric intensive care unit.

**Table 3.** Adjusted associations with study-defined neurodevelopmental condition status.

| **Outcome**<sup>a,b</sup> | **Analyzed n<br>with / without NDC** | **Effect measure** | Estimate [95% CI] | **Raw p** | Holm-adjusted p<sup>a</sup> |
|---|---|---|---|---|---|
| **Primary outcome** |  |  |  |  |  |
| Discharge CGI-I<sup>c,d</sup> | 191 / 277 | Common odds ratio | 0.73 [0.50, 1.07] | .103 | Not applied |
| **Principal secondary outcomes** |  |  |  |  |  |
| Combined length of stay<sup>e</sup> | 181 / 252 | Ratio of expected means | 0.72 [0.56, 0.92] | .008 | .032 |
| Peak benzodiazepine dose<sup>e</sup> | 184 / 273 | Ratio of expected means | 0.96 [0.81, 1.14] | .624 | .649 |
| Received ECT<sup>f</sup> | 191 / 278 | Odds ratio | 1.38 [0.73, 2.63] | .325 | .649 |
| Discharge BFCRS<sup>e</sup> | 105 / 132 | Mean difference, points | 1.30 [0.22, 2.38] | .019 | .056 |

<sup>a</sup> The primary CGI-I p value was unadjusted. Holm correction was applied across the four secondary outcomes. Confidence intervals are individual 95% intervals and were not adjusted for multiplicity. Sensitivity analyses are reported in Supplemental Tables S5 and S6.
<sup>b</sup> BFCRS = Bush-Francis Catatonia Rating Scale; CGI-I = Clinical Global Impressions-Improvement; CI = confidence interval; ECT = electroconvulsive therapy; LOS = length of stay; NDC = neurodevelopmental condition.
<sup>c</sup> Models adjusted for age, recorded sex, categorical evaluation year, and institution. Patients without a study-defined NDC were the reference group.
<sup>d</sup> CGI-I was analyzed using cumulative-logit ordinal regression. Odds ratios greater than 1 indicate greater odds of a more favorable, lower CGI-I score. Proportional-odds assessment was limited by sparse unfavorable categories.
<sup>e</sup> Positive combined LOS and peak benzodiazepine dose were analyzed using gamma regression with a log link and HC3 covariance. Discharge BFCRS was analyzed using linear regression with HC3 covariance and additional adjustment for index BFCRS.
<sup>f</sup> ECT receipt was analyzed using Firth logistic regression with penalized profile-likelihood inference after unsatisfactory conventional logistic-regression diagnostics. This represented a postdiagnostic analytic amendment.

### Recorded Catatonia Signs

Among patients with available initial BFCRS ratings, those with NDC more frequently presented with impulsivity (46.3% vs 28.5%; difference, 17.8 percentage points; *q* = .008) and combativeness (32.2% vs 14.6%; difference, 17.6 percentage points; *q* = .003). These were the only individual catatonia signs that remained significant after correction for multiple comparisons (Figure 2; Supplemental Table S7). When signs were grouped into psychomotor domains, patients with NDC had more signs recorded in the increased (Holm-adjusted *p* = .001) and abnormal (Holm-adjusted *p* < .001) psychomotor behavior domains. The decreased psychomotor behavior domain did not differ significantly between groups (Holm-adjusted *p* = .576; Supplemental Table S3).

**Figure 2.**
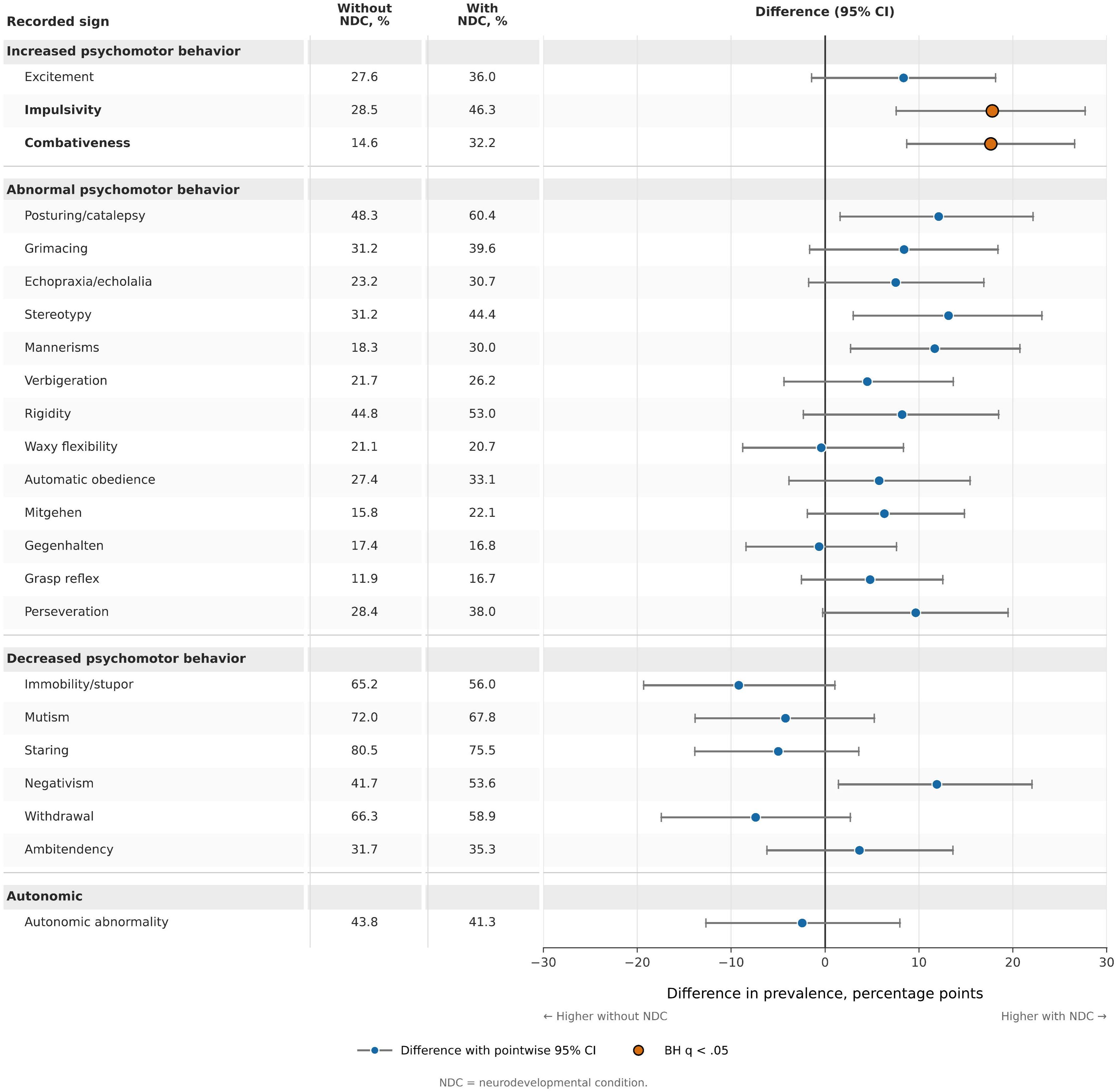
Recorded catatonia signs at the index assessment by study-defined neurodevelopmental condition status. Points show prevalence differences in percentage points, calculated as prevalence with NDC minus prevalence without NDC. Horizontal bars show pointwise 95% confidence intervals, which were not adjusted for multiple comparisons. Orange markers indicate a Benjamini–Hochberg–adjusted *p* value (*q*) below .05 across the 23 sign comparisons. Percentages use the number of patients with an interpretable rating for each sign.

### Hospital Course

Complete combined length of stay was available for 433 of 469 patients (92.3%; 181 with NDC and 252 without). Patients with NDC had shorter hospitalizations (median, 10 vs 17 days; Table 2; Figure 1B), and this difference remained after adjustment (mean LOS ratio, 0.72; 95% CI, 0.56–0.92; Holm-adjusted *p* = .032; Table 3). After excluding the three institutions with previously published patients, the difference was smaller and no longer statistically significant (mean ratio, 0.84; 95% CI, 0.62–1.13; Supplemental Table S6).

### Treatment

Benzodiazepines were administered to all 191 patients (100%) with NDC and 274 of 278 (98.6%) without NDC. Peak benzodiazepine dose did not differ between groups (median peak 24-hour dose, 6.0 mg lorazepam equivalents in both; adjusted mean ratio, 0.96; 95% CI, 0.81–1.14; Holm-adjusted *p* = .649). ECT was indicated for about 15% of patients in each group and it was received by 11.5% with NDC and 8.6% without, with no significant difference after adjustment (odds ratio, 1.38; 95% CI, 0.73–2.63; Holm-adjusted *p* = .649). Additional treatment findings are reported in Table 2 and Supplemental Table S4.

### Discharge BFCRS, Disposition, and Readmission

Paired index and discharge BFCRS total scores were available for 237 patients (105 with NDC and 132 without). BFCRS scores decreased significantly from index assessment to discharge in both groups (median change, −12.0 points [IQR, −18.0 to −7.0] with NDC and −11.0 points [IQR, −15.0 to −6.8] without; Wilcoxon *p* < .001 for both). Scores decreased in 94.3% and 97.0% of patients, respectively. After adjustment for index severity, discharge scores were 1.30 points higher in patients with NDC (95% CI, 0.22–2.38), but this difference did not reach significance after correction for multiple comparisons (Holm-adjusted *p* = .056; Tables 2 and 3).

Most patients were discharged home or to outpatient follow-up: 88.5% of those with NDC and 78.5% of those without, among patients with a recorded disposition (Supplemental Table S4). Readmission for catatonia within the same health system was recorded for 30.0% of patients with NDC and 21.3% of those without. Readmission dates and follow-up time were not collected, so these proportions were not compared statistically. One patient without NDC died during the index hospitalization (Table 2).

## Discussion

In this eight-center cohort of 469 youth hospitalized with catatonia, treatment and clinical improvement were similar between youth with and without NDC, whereas presenting catatonia signs differed. Most patients were much or very much improved at discharge (85.9% with NDC vs 84.8% without), and NDC status was not associated with less improvement. These results extend an earlier two-center study whose patients are partly included in this manuscript.^18^ Although the previous study reported less favorable improvement in some diagnostic subgroups of youth with neurodevelopmental disorders, we found no overall difference in improvement using a larger and more diverse sample.

Our study found notable differences in the symptom profile of catatonia signs at presentation. Impulsivity and combativeness were recorded more often in patients with NDC. Among patients with complete BFCRS ratings for the relevant domain, patients with NDC had a higher proportion of signs recorded per patient in the increased and abnormal psychomotor domains. These findings could reflect differences in catatonia presentation, the recording of behaviors already present at developmental baseline, or both. Clinically, new or markedly worsened impulsivity or combativeness in a child with NDC should prompt assessment for other catatonia signs and comparison with the child’s baseline functioning before attributing to the developmental condition.^36^

Most patients improved substantially, yet many still had catatonia signs recorded at discharge, and adjusted discharge BFCRS scores were somewhat higher in the group with NDC. Remaining signs may reflect incomplete resolution of catatonia, longstanding developmental features captured by the BFCRS, or both. Clinically, discharge is better viewed as a transition than an endpoint: discharge documentation should record residual signs and the current benzodiazepine dose. Outpatient clinicians should monitor for re-emergence of catatonia signs during any benzodiazepine taper. Although readmission proportions could not be compared statistically, the higher recorded readmission rate among patients with NDC reinforces the need for structured follow-up after discharge.^18^

Despite similar improvement, youth with NDC had shorter hospitalizations, although this difference attenuated when three institutions were excluded, suggesting that site practices contribute. Length of stay reflects more than clinical improvement: medical evaluation, transfers between levels of care, availability of outpatient services and ECT, catatonia treatment pathways,^10,19^ and discharge planning all influence when a patient leaves the hospital. In this cohort, patients without NDC more often required psychiatric hospitalization, including transfer from medical to psychiatric care, which lengthens a combined stay (Table 2). Shorter stays should therefore not be read as faster recovery. Future studies should record time to clinical response separately from time to discharge, so that delays from transfers, placement, or access to ECT can be distinguished from slower improvement.

Peak benzodiazepine dose did not differ between groups (median, 6 mg lorazepam equivalents in both). This contrasts with longer-term outpatient studies of autistic youth and adults with catatonia that describe higher maintenance doses.^37^ Hospitalized patients may represent an earlier stage of illness than patients in longer-term outpatient cohorts, and peak inpatient dose and maintenance dose reflect different therapeutic goals. Meta-analytic data in patients 16 years or older suggest that a longer duration of catatonia predicts poorer response to benzodiazepines.^38^ Illness duration was not measured in this cohort, so this explanation could not be tested.

ECT receipt during the index hospitalization was uncommon in both groups and the adjusted analysis did not differ between the groups. Although regulatory approval and professional guidance support the use of ECT for severe or treatment-refractory catatonia,^39–42^ the present study cannot determine why ECT was or was not administered. Potential contributors may include treatment response to benzodiazepines, family preference, transfer requirements, legal restrictions, local availability, and institutional practice patterns.^43–45^

This study has several strengths. To our knowledge, it is the largest patient-level, multisite cohort comparing pediatric catatonia in youth with and without NDC, drawn from eight geographically diverse centers and spanning medical and psychiatric settings. Item-level BFCRS data identified which specific signs differed, rather than relying on total severity scores alone. NDC was defined with an explicit, clinician-reviewed diagnostic crosswalk rather than administrative codes. Finally, sensitivity analyses tested whether findings changed with alternative NDC definitions, adjustment for baseline severity, and the institutions included.

This study has several limitations. Data were extracted retrospectively from routine documentation, assessment practices varied across sites, and CGI-I was assigned by one investigator per site without assessment of interrater reliability. The BFCRS has not been validated in children with NDC, and records did not consistently distinguish new catatonia signs from baseline behaviors; if baseline behaviors were more often recorded as catatonia signs in patients with NDC, differences in signs may be overstated, whereas unrecognized catatonia signs would bias comparisons toward the null. Paired BFCRS totals were available for about half of patients, and index-total availability varied by site, so severity-based findings may not apply to the full cohort. Because NDC was defined from documented diagnoses, some patients without NDC may have had undocumented developmental conditions, which would also bias comparisons toward the null. The observational design does not establish treatment effects: adjustment for site and year cannot remove confounding by unmeasured severity or local practice, peak dose did not capture cumulative or weight-based exposure, and readmissions outside the original health system were not captured. Some patients in this cohort were included in earlier single- and two-center reports. Because those reports could not be linked at the patient level, the sensitivity analysis excluded entire institutions, and some overlap with prior publications may remain. Finally, findings from academic inpatient centers that excluded outpatient-diagnosed catatonia may not generalize to community or outpatient settings.

These findings have two clinical implications. First, catatonia in youth with NDC may present with more increased and abnormal psychomotor signs. Thus, new or worsening impulsivity or aggression from a child’s baseline behaviors should prompt consideration of catatonia rather than attribution to the developmental condition. Second, youth with NDC improved during hospitalization at rates similar to their peers; an NDC diagnosis alone should not lower expectations for inpatient treatment response. Future prospective studies across inpatient and outpatient settings would ideally incorporate caregiver perspectives and assess daily functioning before the catatonic episode, during treatment, and after discharge. These data would provide a stronger basis for testing which pharmacologic and neuromodulatory treatments work best for which children, taking into account their functional impairment, presenting signs, and duration of illness.

Future research in pediatric catatonia should extend beyond treatment response. Catatonia remains a severe and impairing neuropsychiatric condition for which there is no established diagnostic biomarker. Diagnosis therefore relies on clinical examination, patient history, and collateral information. Refining clinical assessment, developing biomarkers, and following children longitudinally may help clarify why some children with neurodevelopmental conditions, psychosis, or medical illness are especially vulnerable to catatonia. A greater understanding of how biological, psychological, and social factors shape that vulnerability may also shed light on the conditions in which catatonia arises and help improve quality of life for affected children.

## Supporting information

Supplemental Package

## Data Availability

Deidentified data were transferred under data use agreements with each participating institution and are not publicly available. Requests may be directed to the corresponding author and require approval under those agreements.

## Abbreviations

(ECT): Electroconvulsive therapy
(CGI-I): Clinical Global Impressions–Improvement
(VUMC): Vanderbilt University Medical Center
(NDC): Neurodevelopmental Condition
(BFCRS): Bush-Francis Catatonia Rating Scale

## Acknowledgments

The authors thank the members of the Catatonia Work Group of the American Academy of Child and Adolescent Psychiatry Physically Ill Child Committee, through which this study was coordinated. Dr. Jinyuan Liu served as our statistical expert.

## Presentation information

Portions of these data were presented at the American Academy of Child and Adolescent Psychiatry’s 73rd Annual Meeting, Atlanta, GA, October 26-31, 2026.

## Authorship Contribution

Conceptualization: JRS, JLiu, JLuccarelli, KB, IB, SL, AP, ED, JC, NG, YI, GT, AK, BC, MG, DQ, TS, SP. Methodology: JRS, JLiu, JLuccarelli. Formal analysis: JRS. Data curation: JRS. Investigation: JRS, JLuccarelli, KB, IB, SL, AP, ED, JC, NG, YI, GT, AK, BC, DQ, TS. Visualization: JRS. Project administration: JRS, KB,MG, and SP. Supervision: JRS, JLiu, KB, MG, SP. Writing – original draft: JRS. Writing – review & editing: JLiu, JLuccarelli, KB, IB, SL, AP, ED, JC, NG, YI, GT, AK, BC, MG, DQ, TS, SP.

## Declaration of Generative AI and AI-Assisted Technologies

Microsoft 365 Copilot was used to assist with manuscript editing and with drafting and debugging Python code for data harmonization, quality-control checks, statistical analyses, and the preparation and formatting of tables and figures. All code, analytic decisions, outputs, results, and interpretations were reviewed and verified by the authors, who take full responsibility for the accuracy and integrity of the manuscript.

