## Supplemental Package for "Catatonia in Hospitalized Youth With and Without Neurodevelopmental Conditions: A Multisite Study"

### Supplemental Methods

#### Ethics and Study Coordination

The Catatonia Work Group of the American Academy of Child and Adolescent Psychiatry Physically Ill Child Committee conducted the study. Each site obtained institutional review board approval or exemption before data collection.

| Participating institution | Protocol identifier |
| --- | --- |
| Boston Children’s Hospital | IRB-P00052054 |
| Children’s Hospital Colorado | COMIRB 25-1345 |
| Children’s Hospital of Philadelphia | 25-023587 |
| Lurie Children’s Hospital | STUDY00000394 |
| Massachusetts General Hospital | 2026P000348 |
| University of Michigan | HUM00274477 |
| Vanderbilt University Medical Center | 250649 |
| Washington University/St. Louis Children’s Hospital | 202504167 |

Vanderbilt University Medical Center coordinated data aggregation and analysis; it was not the central institutional review board. Sites transferred deidentified data after executing data use agreements. Investigators met every two weeks to review case identification, variable definitions, and data extraction.

#### BFCRS Scoring and Data Availability

An individual Bush–Francis Catatonia Rating Scale (BFCRS) sign counted as present if the graded item score was at least 1 or a binary rating indicated presence. Each sign’s denominator included only patients with an interpretable rating for that sign. Missing ratings were not counted as absent.

Binary ratings were not converted to graded totals. Analyses requiring a BFCRS total used eligible graded totals; analyses adjusting for index severity used the graded index total. See Supplemental Table S1 for data availability.

#### Study-Defined Neurodevelopmental Condition

Study-defined neurodevelopmental condition (NDC) required documented autism spectrum disorder, intellectual disability, or a qualifying genetic or syndromic diagnosis. Genetic or syndromic entries qualified if the clinician-reviewed crosswalk assigned both the category “Genetic / syndromic” and the status “Recorded diagnosis.” Suspected, uncertain, rule-out, symptom-only, finding-only, and history-only entries did not qualify through this pathway.

**Supplemental Methods Table. Diagnoses by eligibility for the primary NDC definition**

| Diagnostic category | Documented diagnoses |
| --- | --- |
| **Qualifying diagnoses** | |
| Autism or intellectual disability | Autism spectrum disorder; intellectual disability |
| Genetic or syndromic diagnoses | 15q deletion syndrome; 16p12.2 microdeletion; 16q23.1 deletion; 22q11.2 deletion syndrome; Aicardi syndrome; ataxia-telangiectasia; beta-mannosidosis; CACNA1G mutation; congenital chromosomal disease; Fragile X syndrome; GLUT1 deficiency syndrome; Kleefstra syndrome; Mayer-Rokitansky-Kuster-Hauser syndrome; oculofaciocardiodental syndrome (BCOR gene mutation); Phelan-McDermid syndrome; Salla disease; septo-optic dysplasia sequence; trisomy 10p; trisomy 21 |
| **Diagnoses that did not independently qualify** | |
| Attention-deficit/hyperactivity disorder (ADHD) | ADHD, combined presentation; ADHD, predominantly hyperactive presentation; ADHD, unspecified presentation |
| Developmental delay and related diagnoses | Developmental delay; global developmental delay; developmental nonverbal disorder |
| Cerebral palsy | Cerebral palsy; hemiplegic cerebral palsy; spastic diplegic cerebral palsy |
| Speech, language, and communication diagnoses | Language delay; mixed receptive-expressive language disorder; social pragmatic communication disorder; speech and language delay; speech delay |
| Learning disorders | Dyslexia; specific learning disorder |
| Other developmental diagnoses | Childhood disintegrative disorder; other disorders of psychological development; pervasive developmental disorder; unspecified neurodevelopmental disorder |
| Other medical condition | Wilson disease |

*A diagnosis listed as not independently qualifying did not rule out NDC if the patient had a separate qualifying diagnosis.*

**Broader NDC classification (sensitivity analysis).** The broader sensitivity analysis used the neurodevelopmental-disorder field recorded by each site during data extraction ($n = 244$), rather than the clinician-reviewed crosswalk. This field included patients with developmental diagnoses outside the primary definition, such as those listed above as not independently qualifying, and did not include every patient who met the primary definition. It therefore represents an alternative, site-recorded classification rather than an expansion of the primary NDC group. Results are reported in Supplemental Table S5.

### Supplemental Table S1. Institutional contribution and analysis availability

| Characteristic[d] | With study-defined NDC (n = 191) | Without study-defined NDC (n = 278) |
| --- | --- | --- |
| **Patients contributed by institution, n**[a] | | |
| Boston Children’s Hospital | 21 | 44 |
| Children’s Hospital Colorado | 8 | 25 |
| Children’s Hospital of Philadelphia | 20 | 30 |
| Lurie Children’s Hospital | 13 | 27 |
| Massachusetts General Hospital | 8 | 19 |
| University of Michigan Health | 27 | 18 |
| St. Louis Children’s Hospital | 17 | 28 |
| Vanderbilt University Medical Center | 77 | 87 |
| **Analysis availability, n/N (%)** | | |
| CGI-I | 191/191 (100.0) | 277/278 (99.6) |
| Eligible index BFCRS total | 156/191 (81.7) | 218/278 (78.4) |
| Discharge BFCRS | 111/191 (58.1) | 143/278 (51.4) |
| Paired index/discharge BFCRS | 105/191 (55.0) | 132/278 (47.5) |
| Complete combined LOS | 181/191 (94.8) | 252/278 (90.6) |
| Interpretable peak benzodiazepine dose[b] | 184/191 (96.3) | 274/278 (98.6) |
| Positive peak benzodiazepine dose[b] | 184/191 (96.3) | 273/278 (98.2) |
| Interpretable discharge benzodiazepine dose | 186/191 (97.4) | 273/278 (98.2) |
| Recorded readmission status | 190/191 (99.5) | 277/278 (99.6) |
| CGI-I plus eligible index BFCRS | 156/191 (81.7) | 217/278 (78.1) |
| **Coding and treatment-field completeness, n/N (%)** | | |
| Binary item-coding flag present[c] | 5/191 (2.6) | 8/278 (2.9) |
| Complete medication-class count | 172/191 (90.1) | 248/278 (89.2) |
| Benzodiazepine-only classification unresolved | 10/191 (5.2) | 7/278 (2.5) |
| **Eligible index BFCRS total by institution, n/N (%)**[e] | | |
| Boston Children’s Hospital | 16/21 (76.2) | 27/44 (61.4) |
| Children’s Hospital Colorado | 4/8 (50.0) | 15/25 (60.0) |
| Children’s Hospital of Philadelphia | 18/20 (90.0) | 28/30 (93.3) |
| Lurie Children’s Hospital | 6/13 (46.2) | 12/27 (44.4) |
| Massachusetts General Hospital | 8/8 (100.0) | 19/19 (100.0) |
| University of Michigan Health | 17/27 (63.0) | 12/18 (66.7) |
| St. Louis Children’s Hospital | 11/17 (64.7) | 20/28 (71.4) |
| Vanderbilt University Medical Center | 76/77 (98.7) | 85/87 (97.7) |

[a] Institution rows report patient counts. All other rows report n/N (%). Rows for primary CGI-I model eligibility and recorded ECT receipt were omitted because they duplicated CGI-I availability or were complete in both cohorts, respectively.

[b] Interpretable peak-dose availability includes zero-dose observations; the positive-dose row identifies patients eligible for the gamma model restricted to positive peak benzodiazepine doses.

[c] The binary item-coding flag is not a missingness measure. Interpretable binary item endorsements could contribute to item-presence analyses but were not reconstructed as graded BFCRS severity totals.

[d] BFCRS = Bush-Francis Catatonia Rating Scale; CGI-I = Clinical Global Impressions-Improvement; ECT = electroconvulsive therapy; LOS = length of stay; NDC = neurodevelopmental condition.

[e] Availability of eligible index BFCRS totals varied by institution. Patients with and without an index total were similar in NDC status (41.7% vs 36.8%), sex (44.9% vs 53.7% female), and age (median, 15 years in both), consistent with differences in site documentation practices.

### Supplemental Table S2. Recorded primary discharge diagnoses

| | With NDC[a]<br>(n = 191) | Without NDC<br>(n = 278) |
| --- | --- | --- |
| **Psychiatric and neurodevelopmental labels** | | |
| Anxiety / OCD / trauma | 3/191 (1.6%) | 5/276 (1.8%) |
| Eating disorder | 0/191 (0.0%) | 1/276 (0.4%) |
| Mood disorder | 7/191 (3.7%) | 23/276 (8.3%) |
| Neurodevelopmental | 36/191 (18.8%) | 1/276 (0.4%) |
| Psychotic disorder | 19/191 (9.9%) | 69/276 (25.0%) |
| **Neurologic and neuroimmune labels** | | |
| Encephalopathy / delirium | 1/191 (0.5%) | 8/276 (2.9%) |
| Epilepsy / seizures | 2/191 (1.0%) | 2/276 (0.7%) |
| Functional neurologic disorder | 0/191 (0.0%) | 1/276 (0.4%) |
| Neuroimmune / inflammatory | 1/191 (0.5%) | 36/276 (13.0%) |
| Other neurologic / movement | 1/191 (0.5%) | 0/276 (0.0%) |
| **Other medical labels** | | |
| Autoimmune / systemic | 0/191 (0.0%) | 1/276 (0.4%) |
| Cardiovascular | 1/191 (0.5%) | 1/276 (0.4%) |
| Feeding / nutrition | 2/191 (1.0%) | 1/276 (0.4%) |
| Gastrointestinal | 1/191 (0.5%) | 0/276 (0.0%) |
| Genetic / syndromic | 1/191 (0.5%) | 0/276 (0.0%) |
| Infection | 0/191 (0.0%) | 1/276 (0.4%) |
| Injury / trauma | 1/191 (0.5%) | 0/276 (0.0%) |
| Medication / toxic syndrome | 1/191 (0.5%) | 1/276 (0.4%) |
| Oncology / hematology | 1/191 (0.5%) | 0/276 (0.0%) |
| Renal / genitourinary | 1/191 (0.5%) | 0/276 (0.0%) |
| Respiratory / sleep | 1/191 (0.5%) | 0/276 (0.0%) |
| Systemic inflammatory condition | 0/191 (0.0%) | 1/276 (0.4%) |
| Wilson's disease | 0/191 (0.0%) | 1/276 (0.4%) |
| **Catatonia and other recorded labels** | | |
| Catatonia | 83/191 (43.5%) | 103/276 (37.3%) |
| History or status recorded as primary discharge label | 1/191 (0.5%) | 1/276 (0.4%) |
| Substance use / exposure | 0/191 (0.0%) | 1/276 (0.4%) |
| Symptom or finding recorded as primary discharge diagnosis | 27/191 (14.1%) | 16/276 (5.8%) |
| Uncertain or unconfirmed recorded primary discharge label | 0/191 (0.0%) | 2/276 (0.7%) |
| Missing/unknown | 0/191 (0.0%) | 2/278 (0.7%) |

[a] Values are n/N (%). The missing or unknown row uses the full cohort denominator. Groupings are descriptive; first-listed discharge labels do not establish the cause of catatonia or the prevalence of associated diagnoses

### Supplemental Table S3. Percentage of BFCRS signs recorded per patient within each psychomotor domain, by NDC status

| Domain<br>(number of items)[c,d] | With study-defined NDC<br>median % [IQR]; n[a] | Without study-defined NDC<br>median % [IQR]; n[a] | Rank-biserial effect<br>with versus without NDC[b] | Holm-adjusted p[b] |
| --- | --- | --- | --- | --- |
| **Increased (3)** | **33.3 [0.0, 66.7]; 149** | **0.0 [0.0, 33.3]; 198** | **0.199** | **.001** |
| **Abnormal (13)** | **30.8 [15.4, 46.2]; 149** | **23.1 [15.4, 38.5]; 197** | **0.256** | **$<$.001** |
| Decreased (6) | 66.7 [33.3, 83.3]; 149 | 66.7 [50.0, 83.3]; 199 | −0.034 | .576 |

[a] For each patient, the domain summary was the proportion of constituent items recorded as present, expressed as a percentage. All constituent items were required to be observed. Domain medians do not represent the percentage of patients meeting a domain diagnosis.

[b] Two-sided Mann-Whitney tests compared the full domain-score distributions rather than medians alone. Positive rank-biserial effects indicate higher domain proportions among patients with a study-defined NDC. Holm correction was applied across the three domain comparisons; raw p values are omitted. The rank-biserial correlation ranges from −1 to 1; it is the difference between the probability that a randomly selected patient with NDC has a higher domain score than one without NDC and the reverse. Positive values indicate higher scores with NDC.

[c] Increased domain: excitement, impulsivity, and combativeness. Abnormal domain: posturing/catalepsy, grimacing, echopraxia/echolalia, stereotypy, mannerisms, verbigeration, rigidity, waxy flexibility, automatic obedience, mitgehen, gegenhalten, grasp reflex, and perseveration. Decreased domain: immobility/stupor, mutism, staring, negativism, withdrawal, and ambitendency. Autonomic abnormality was examined separately.

[d] The domains organize recorded signs descriptively and are not independently validated pediatric catatonia subtypes. IQR = interquartile range; NDC = neurodevelopmental condition.

### Supplemental Table S4. Additional catatonia-directed treatments during the index hospitalization and recorded discharge disposition

| Characteristic[a,d] | With study-defined NDC (n = 191) | Without study-defined NDC (n = 278) |
| --- | --- | --- |
| **Additional catatonia-directed treatments** | | |
| Mood stabilizer/antiepileptic | 14/189 (7.4) | 18/276 (6.5) |
| Memantine | 7/191 (3.7) | 11/278 (4.0) |
| Amantadine | 3/191 (1.6) | 9/278 (3.2) |
| Zolpidem | 2/174 (1.1) | 6/250 (2.4) |
| **Recorded treatment pattern** | | |
| Recorded benzodiazepine-only treatment pattern[b] | 110/181 (60.8) | 148/271 (54.6) |
| **Recorded discharge status or destination[c]** | | |
| Home or outpatient follow-up | 169/191 (88.5) | 216/275 (78.5) |
| Inpatient psychiatric care | 7/191 (3.7) | 14/275 (5.1) |
| Other or unclear | 4/191 (2.1) | 13/275 (4.7) |
| Inpatient rehabilitation | 0/191 (0.0) | 14/275 (5.1) |
| Partial hospitalization program | 3/191 (1.6) | 8/275 (2.9) |
| Transfer to another hospital or facility | 4/191 (2.1) | 7/275 (2.5) |
| Residential or long-term care | 4/191 (2.1) | 2/275 (0.7) |
| Deceased | 0/191 (0.0) | 1/275 (0.4) |
| **Disposition availability[c]** | | |
| Missing or unknown disposition | 0/191 (0.0) | 3/278 (1.1) |

[a] Values are n/N (%). Medication categories may overlap. Rows with no observed patients in either cohort were omitted.

[b] The recorded benzodiazepine-only treatment pattern required benzodiazepine use without recorded initiation of another study-captured medication class or ECT receipt. Patients with unresolved classification were excluded.

[c] Known-disposition percentages use patients with an interpretable disposition. Missing or unknown disposition uses the full cohort denominator. Disposition does not measure recovery or discharge readiness.

[d] ECT = electroconvulsive therapy; NDC = neurodevelopmental condition.

### Supplemental Table S5. CGI-I sensitivity analyses and threshold-specific diagnostics

| Analysis[a,d,c] | **Analyzed n** | **Adjusted OR [95% CI]** | **Raw p** |
|---|---|---|---|
| Primary model and planned sensitivity analyses[d] | | | |
| Primary adjusted model | 468 | 0.73 [0.50, 1.07] | .103 |
| BFCRS subset: primary adjustment | 373 | 0.68 [0.44, 1.07] | .095 |
| BFCRS subset: add index BFCRS | 373 | 0.67 [0.42, 1.05] | .082 |
| Broader neurodevelopmental-condition definition | 468 | 0.78 [0.53, 1.14] | .199 |
| Autism or ID definition; exclude genetic-only patients | 458 | 0.72 [0.49, 1.06] | .101 |
| Exclude confirmed co-occurring delirium | 458 | 0.72 [0.49, 1.06] | .095 |
| **Leave-one-institution-out analyses** | | | |
| Omit Boston Children’s Hospital | 403 | 0.70 [0.46, 1.05] | .083 |
| Omit Children’s Hospital Colorado | 435 | 0.69 [0.46, 1.02] | .063 |
| Omit Children’s Hospital of Philadelphia | 418 | 0.65 [0.43, 0.98] | .039 |
| Omit Lurie Children’s Hospital | 428 | 0.67 [0.44, 1.01] | .054 |
| Omit Massachusetts General Hospital | 441 | 0.67 [0.45, 0.99] | .044 |
| Omit University of Michigan Health | 423 | 0.83 [0.56, 1.23] | .351 |
| Omit St. Louis Children’s Hospital | 423 | 0.74 [0.49, 1.10] | .140 |
| Omit Vanderbilt University Medical Center | 305 | 0.97 [0.61, 1.54] | .900 |
| Post hoc three-institution exclusion analysis[e] | | | |
| Exclude Vanderbilt University Medical Center, Massachusetts General Hospital, and Boston Children’s Hospital | 213 | 0.87 [0.50, 1.51] | .616 |
| Estimable threshold-specific diagnostics[f] | | | |
| CGI-I $\leq 1$ versus $>1$ | 468 | 0.65 [0.41, 1.04] | .072 |
| CGI-I $\leq 2$ versus $>2$ | 468 | 0.81 [0.46, 1.44] | .477 |

[a] Ordinal models adjusted for age, recorded sex, categorical evaluation year, and institution unless index BFCRS was explicitly added. An odds ratio greater than 1 indicates greater odds of a more favorable, lower CGI-I score among patients with a study-defined NDC.

[b] Supporting p values are unadjusted and do not replace the primary ordinal test. Leave-one-institution-out analyses evaluate sensitivity to cohort composition and should not be interpreted as comparisons of institutional performance.

[c] BFCRS = Bush-Francis Catatonia Rating Scale; CGI-I = Clinical Global Impressions-Improvement; CI = confidence interval; ID = intellectual disability; NDC = neurodevelopmental condition; OR = odds ratio

[d] The broader neurodevelopmental-condition sensitivity used the harmonized site-recorded neurodevelopmental-disorder field (n = 244), which included developmental diagnoses outside the primary definition and did not include every patient meeting the primary definition. The autism-or-ID sensitivity excluded genetic-only patients rather than reclassifying them as patients without a study-defined NDC.

[e]The post hoc three-institution exclusion analysis excluded Vanderbilt University Medical Center, Massachusetts General Hospital, and Boston Children's Hospital because those institutions contributed patients to related prior publications. The model used the same covariates as the primary model, with institution represented among the five remaining sites. Site-level exclusion does not establish that every excluded patient appeared in a prior publication. The p value is unadjusted.

[f] Threshold-specific models used binary logistic regression with the same covariates; an odds ratio greater than 1 indicates greater odds of CGI-I at or below the stated cutoff. Models without a fitted estimate were omitted from the body of the table: CGI-I $\leq 3$ versus $>3$; CGI-I $\leq 4$, $\leq 5$, or $\leq 6$.

### Supplemental Table S6. Length-of-stay and peak-dose sensitivity analyses

| Analysis[b,d,e] | **Analyzed n** | **Adjusted mean ratio [95% CI]** | **Raw p** |
| --- | --- | --- | --- |
| Combined LOS models[a] | | | |
| Primary adjusted model | 433 | 0.72 [0.56, 0.92] | .008 |
| BFCRS subset: primary adjustment | 346 | 0.79 [0.60, 1.04] | .097 |
| BFCRS subset: add index BFCRS | 346 | 0.79 [0.60, 1.04] | .094 |
| **LOS leave-one-institution-out analyses** | | | |
| Omit Boston Children’s Hospital | 375 | 0.71 [0.57, 0.89] | .003 |
| Omit Children’s Hospital Colorado | 401 | 0.70 [0.54, 0.91] | .008 |
| Omit Children’s Hospital of Philadelphia | 398 | 0.67 [0.51, 0.86] | .002 |
| Omit Lurie Children’s Hospital | 394 | 0.70 [0.54, 0.92] | .010 |
| Omit Massachusetts General Hospital | 409 | 0.73 [0.56, 0.94] | .016 |
| Omit University of Michigan Health | 388 | 0.68 [0.52, 0.88] | .004 |
| Omit St. Louis Children’s Hospital | 389 | 0.77 [0.59, 1.00] | .05004 |
| Omit Vanderbilt University Medical Center | 277 | 0.79 [0.58, 1.08] | .137 |
| Post hoc three-institution exclusion analysis[f] | | | |
| Exclude Vanderbilt University Medical Center, Massachusetts General Hospital, and Boston Children’s Hospital | 195 | 0.84 [0.62, 1.13] | .247 |
| Positive peak-dose influence analysis[c] | | | |
| Primary positive-dose model | 457 | 0.96 [0.81, 1.14] | .624 |
| Exclude source-confirmed 140-mg observation | 456 | 0.99 [0.84, 1.16] | .872 |

[a] Models used gamma distributions, log links, HC3 covariance, and adjustment for age, recorded sex, categorical evaluation year, and institution. Ratios less than 1 indicate lower expected positive values among patients with a study-defined NDC.

[b] The BFCRS-subset analyses used the same restricted sample before and after adding index BFCRS. Comparing those rows distinguishes the effect of adding severity adjustment from the effect of restricting the sample.

[c] The source-confirmed 140-mg observation was retained in the primary positive-dose model. No observation was removed solely because of an influence diagnostic. Sensitivity-analysis p values are unadjusted, and the prespecified four-outcome Holm family was not recomputed.

[d] A p value may be displayed with additional decimal precision when rounding to three decimals would obscure which side of .05 the unrounded value falls. Confidence intervals are individual rather than simultaneous.

[e] BFCRS = Bush-Francis Catatonia Rating Scale; CI = confidence interval; LOS = length of stay; NDC = neurodevelopmental condition

[f] The post hoc three-institution exclusion analysis excluded Vanderbilt University Medical Center, Massachusetts General Hospital, and Boston Children's Hospital because those institutions contributed patients to related prior publications. The model used the same covariates as the primary LOS model, with institution represented among the five remaining sites. Site-level exclusion does not establish that every excluded patient appeared in a prior publication. The p value is unadjusted and was not incorporated into the prespecified Holm family.

### Supplemental Table S7. Recorded index catatonia signs by study-defined neurodevelopmental condition status

| BFCRS item[a,c] | With study-defined NDC<br>n/N (%) | Without study-defined NDC<br>n/N (%) | Prevalence difference<br>(percentage points)<br>[b] | BH-adjusted q[b] |
| --- | --- | --- | --- | --- |
| **Increased psychomotor behavior** | | | | |
| Excitement | 54/150 (36.0) | 55/199 (27.6) | 8.4 | .260 |
| Impulsivity | 69/149 (46.3) | 57/200 (28.5) | 17.8 | .008 |
| Combativeness | 48/149 (32.2) | 29/199 (14.6) | 17.6 | .003 |
| **Abnormal psychomotor behavior** | | | | |
| Posturing/catalepsy | 90/149 (60.4) | 100/207 (48.3) | 12.1 | .122 |
| Grimacing | 59/149 (39.6) | 63/202 (31.2) | 8.4 | .260 |
| Echopraxia/echolalia | 46/150 (30.7) | 47/203 (23.2) | 7.5 | .273 |
| Stereotypy | 67/151 (44.4) | 64/205 (31.2) | 13.2 | .082 |
| Mannerisms | 45/150 (30.0) | 37/202 (18.3) | 11.7 | .082 |
| Verbigeration | 39/149 (26.2) | 44/203 (21.7) | 4.5 | .478 |
| Rigidity | 80/151 (53.0) | 90/201 (44.8) | 8.2 | .273 |
| Waxy flexibility | 31/150 (20.7) | 43/204 (21.1) | −0.4 | 1.000 |
| Automatic obedience | 50/151 (33.1) | 55/201 (27.4) | 5.7 | .403 |
| Mitgehen | 33/149 (22.1) | 32/202 (15.8) | 6.3 | .291 |
| Gegenhalten | 25/149 (16.8) | 35/201 (17.4) | −0.6 | 1.000 |
| Grasp reflex | 25/150 (16.7) | 24/202 (11.9) | 4.8 | .330 |
| Perseveration | 57/150 (38.0) | 57/201 (28.4) | 9.6 | .215 |
| **Decreased psychomotor behavior** | | | | |
| Immobility/stupor | 84/150 (56.0) | 133/204 (65.2) | −9.2 | .260 |
| Mutism | 103/152 (67.8) | 149/207 (72.0) | −4.2 | .502 |
| Staring | 114/151 (75.5) | 165/205 (80.5) | −5.0 | .403 |
| Negativism | 81/151 (53.6) | 86/206 (41.7) | 11.9 | .122 |
| Withdrawal | 89/151 (58.9) | 136/205 (66.3) | −7.4 | .299 |
| Ambitendency | 53/150 (35.3) | 64/202 (31.7) | 3.7 | .568 |
| **Autonomic finding** | | | | |
| Autonomic abnormality | 62/150 (41.3) | 88/201 (43.8) | −2.4 | .727 |

[a] Presence was defined as a valid graded BFCRS item score of at least 1 or an interpretable binary endorsement. Missing or uninterpretable entries were not treated as absent; denominators are item-specific.

[b] Prevalence differences are shown in percentage points (with NDC minus without NDC). Two-sided Fisher exact p values were adjusted across the 23 signs using the Benjamini-Hochberg procedure. Adjusted p values are denoted q; unadjusted p values are not shown.

[c] Item comparisons were not adjusted for covariates. Domain-level summaries are reported in Supplemental Table S3. Recorded signs were not systematically established as changes from developmental baseline.

BFCRS = Bush-Francis Catatonia Rating Scale; BH = Benjamini-Hochberg; NDC = neurodevelopmental condition.

### STROBE Statement—Checklist of items that should be included in reports of cohort studies

**Manuscript:** Catatonia in Hospitalized Youth With and Without Neurodevelopmental Conditions: A Multisite Study | **Design:** Retrospective cohort study | **Journal:** *Journal of the American Academy of Child and Adolescent Psychiatry*

Page numbers refer to the main manuscript file, beginning with the Abstract as page 1 (title page submitted separately). Exposed group = study-defined neurodevelopmental condition (NDC); unexposed = without NDC.

| | Item No. | Recommendation | Location in manuscript | Relevant text from manuscript |
|---|---|---|---|---|
| **Title and abstract** | | | | |
| Title and abstract | 1 | (*a*) Indicate the study’s design with a commonly used term in the title or the abstract | Abstract, p. 1 | Abstract Method: “This retrospective cohort study included patients aged 18 years or younger at admission hospitalized with catatonia at 8 US academic medical centers from 2018 through 2024.” Title (title page) identifies a multisite study. |
| | | (*b*) Provide in the abstract an informative and balanced summary of what was done and what was found | Abstract, p. 1 | Structured abstract reports design, exposure definition, primary and secondary outcomes, adjustment covariates, primary result (adjusted OR 0.73; 95% CI 0.50–1.07), sign differences with q values, and LOS result with attenuation after excluding 3 institutions. |
| **Introduction** | | | | |
| Background/rationale | 2 | Explain the scientific background and rationale for the investigation being reported | Introduction, pp. 1–2 | Describes pediatric catatonia, diagnostic overshadowing in youth with NDC, preliminary evidence of less robust improvement, and the limited prior two-center study of 165 patients (ref 18). |
| Objectives | 3 | State specific objectives, including any prespecified hypotheses | Introduction, final paragraph, p. 2 | “The primary objective was to determine whether clinical improvement at discharge, measured by the [CGI-I] … differed between patients with and without a study-defined NDC. We also compared recorded catatonia signs, hospital length of stay, peak benzodiazepine dose, ECT receipt, and discharge catatonia severity.” |
| **Methods** | | | | |
| Study design | 4 | Present key elements of study design early in the paper | Methods, Study Design and Participants, p. 2 | Retrospective cohort study across eight US academic medical centers, coordinated through the AACAP Physically Ill Child Committee Catatonia Work Group; reported per STROBE (ref 28). |
| Setting | 5 | Describe the setting, locations, and relevant dates, including periods of recruitment, exposure, follow-up, and data collection | Methods, Study Design and Participants, pp. 2–3; Supplemental Methods; Supplemental Table S1 | Medical or psychiatric inpatient settings at eight US academic centers; hospitalizations between January 1, 2018, and January 1, 2025. Participating institutions and IRB protocol identifiers listed in Supplemental Methods; contributions by institution in Supplemental Table S1. Recorded catatonia readmission within the original health system during the study period (Table 2). |
| Participants | 6 | (*a*) *Cohort study*—Give the eligibility criteria, and the sources and methods of selection of participants. Describe methods of follow-up | Methods, Study Design and Participants, p. 3 | Identified through retrospective review of health-system records; age ≤18 years at admission with catatonia documented in a psychiatric consultation note or medical-team discharge summary; first recorded inpatient catatonia hospitalization (index). Exclusions: outpatient diagnosis before admission, no inpatient admission, hospitalization not completed by January 1, 2025. Outcomes assessed at discharge; readmissions outside the original health system were not captured. |
| | | (*b*) *Cohort study*—For matched studies, give matching criteria and number of exposed and unexposed | Not applicable (not a matched study) | Exposed (study-defined NDC) n = 191; unexposed n = 278 (Results, p. 6; Table 1). |

| | Item No. | Recommendation | Location in manuscript | Relevant text from manuscript |
|---|---|---|---|---|
| Variables | 7 | Clearly define all outcomes, exposures, predictors, potential confounders, and effect modifiers. Give diagnostic criteria, if applicable | Methods, Data Collection and Neurodevelopmental Classification, p. 3; Outcomes and Catatonia Measures, p. 4; Statistical Analysis, p. 5; Supplemental Methods | Exposure: study-defined NDC (documented autism, intellectual disability, or qualifying genetic/syndromic diagnosis via clinician-reviewed crosswalk; qualifying and nonqualifying diagnoses listed in Supplemental Methods). Primary outcome: discharge CGI-I. Secondary: combined LOS, peak 24-hour benzodiazepine dose (lorazepam equivalents), ECT receipt, discharge BFCRS. Covariates: age, recorded sex, evaluation year, institution (plus index BFCRS for discharge BFCRS). |
| Data sources/ measurement | 8* | For each variable of interest, give sources of data and details of methods of assessment (measurement). Describe comparability of assessment methods if there is more than one group | Methods, pp. 3–4; Supplemental Methods | Clinical records abstracted with a standardized datasheet and common variable definitions. CGI-I retrospectively rated by one investigator per site. BFCRS sign presence = graded item ≥1 or interpretable binary “present”; graded totals only; domains per Walther et al (ref 32). Benzodiazepine conversion factors specified (refs 33–34). |
| Bias | 9 | Describe any efforts to address potential sources of bias | Methods, pp. 3, 5; Discussion, Limitations, p. 9 | Common datasheet and definitions; biweekly investigator consensus meetings; harmonization and quality checks for duplicates, out-of-range values, and inconsistencies with source-record review; clinician-reviewed NDC crosswalk; adjustment for site and year; institution-level exclusion of sites with previously published patients; directions of potential bias discussed in Limitations. |
| Study size | 10 | Explain how the study size was arrived at | Methods, Study Design and Participants, p. 3 | “Study size was determined by the number of eligible patients identified by participating institutions.” |
| Quantitative variables | 11 | Explain how quantitative variables were handled in the analyses. If applicable, describe which groupings were chosen and why | Methods, Outcomes and Statistical Analysis, pp. 4–5 | CGI-I analyzed as ordinal (1–7) without collapsing; 1–2 combined only for descriptive summary. LOS and peak dose analyzed as positive, right-skewed outcomes (gamma, log link). Benzodiazepines converted to lorazepam equivalents. Evaluation year and institution entered as categorical terms. BFCRS domain score = % of domain items present, computed only when all domain items were rated. |
| Statistical methods | 12 | (*a*) Describe all statistical methods, including those used to control for confounding | Methods, Statistical Analysis, p. 5 | Ordinal logistic regression (CGI-I); gamma regression with log link (LOS, peak dose); Firth logistic regression (ECT receipt; ref 35); linear regression (discharge BFCRS, adjusted for index BFCRS); all adjusted for age, sex, categorical year, institution. Holm correction across four secondary outcomes and three domains; Benjamini–Hochberg across 23 signs; Fisher exact tests with Newcombe CIs; Mann–Whitney with rank-biserial effects; Wilcoxon signed-rank for within-group BFCRS change. |
| | | (*b*) Describe any methods used to examine subgroups and interactions | Not applicable | No subgroup or interaction analyses were performed. Alternative NDC definitions (broader site-recorded classification; autism/ID excluding genetic-only patients) were examined as sensitivity analyses (Methods, Sensitivity analyses, p. 5; Supplemental Table S5). |
| | | (*c*) Explain how missing data were addressed | Methods, Statistical Analysis, p. 5; Supplemental Methods; Supplemental Table S1 | “Analyses used available data without imputation; denominators varied according to the measures and covariates required for each analysis.” Missing BFCRS ratings not counted as absent. Patients with and without index BFCRS totals compared (Fisher exact, Mann–Whitney, $\chi^2$ tests). |
| | | (*d*) *Cohort study*—If applicable, explain how loss to follow-up was addressed | Not applicable; Results, p. 7 | Primary and secondary outcomes were assessed at discharge from the index hospitalization. “Readmission dates and follow-up time were not collected, so these proportions were not compared statistically.” |
| | | (*e*) Describe any sensitivity analyses | Methods, Sensitivity analyses, pp. 5–6 | CGI-I and LOS models with and without index BFCRS in the same subset; alternative NDC definitions; exclusion of confirmed co-occurring delirium; omission of individual institutions; exclusion of an influential peak-dose observation; post hoc exclusion of VUMC, MGH, and BCH (institution-level, not patient-level deduplication). |

| | Item No. | Recommendation | Location in manuscript | Relevant text from manuscript |
|---|---|---|---|---|
| **Results** | | | | |
| Participants | 13* | (a) Report numbers of individuals at each stage of study—eg numbers potentially eligible, examined for eligibility, confirmed eligible, included in the study, completing follow-up, and analysed | Methods, p. 3; Results, Cohort Characteristics, p. 6; Table 3; Supplemental Table S1 | 469 included (191 with NDC, 278 without). Analyzed numbers per outcome reported (CGI-I 468; LOS 433; paired BFCRS 237; peak dose 457) in Results, Table 3, and Supplemental Table S1. “Aggregate screening and exclusion counts were not available across all sites.” |
| | | (b) Give reasons for non-participation at each stage | Methods, p. 3 | Exclusion criteria stated. “Aggregate screening and exclusion counts were not available across all sites.” |
| | | (c) Consider use of a flow diagram | Supplemental Table S1 | Flow diagram not provided. Institutional contributions and analysis availability are presented in Supplemental Table S1. |
| Descriptive data | 14* | (a) Give characteristics of study participants (eg demographic, clinical, social) and information on exposures and potential confounders | Results, p. 6; Table 1; Supplemental Table S2 | Age, recorded sex, race, ethnicity, institution, evaluation year, NDC diagnostic subgroups, and index BFCRS presented by NDC status (Table 1); primary discharge diagnoses (Supplemental Table S2). |
| | | (b) Indicate number of participants with missing data for each variable of interest | Table 1; Table 2; Supplemental Table S1; Supplemental Table S7 | Observed denominators (n/N) and missing/unknown rows reported for demographics; availability of CGI-I, BFCRS, LOS, dose, and readmission data by NDC status in Supplemental Table S1; item-specific denominators in Supplemental Table S7. |
| | | (c) *Cohort study*—Summarise follow-up time (eg, average and total amount) | Results, p. 7; Table 2 | Index hospitalization: median combined LOS 10.0 [IQR 5.0–25.0] days with NDC and 17.0 [8.0–43.0] days without (Table 2). “Readmission dates and follow-up time were not collected.” |
| Outcome data | 15* | *Cohort study*—Report numbers of outcome events or summary measures over time | Results, pp. 6–7; Table 2; Figure 1; Supplemental Tables S3, S4, S7 | CGI-I distribution by group (Table 2; Figure 1A); LOS (Figure 1B); benzodiazepine dose, ECT indication and receipt; discharge and change in BFCRS; disposition; recorded readmission (30.0% vs 21.3%); one death. |
| Main results | 16 | (*a*) Give unadjusted estimates and, if applicable, confounder-adjusted estimates and their precision (eg, 95% confidence interval). Make clear which confounders were adjusted for and why they were included | Results, pp. 6–7; Tables 2 and 3; Figure 2 | Unadjusted group summaries (Table 2) and unadjusted prevalence differences with 95% CIs for signs (Figure 2; Supplemental Table S7). Adjusted estimates with 95% CIs (Table 3): CGI-I OR 0.73 (0.50–1.07); LOS ratio 0.72 (0.56–0.92); peak dose ratio 0.96 (0.81–1.14); ECT OR 1.38 (0.73–2.63); discharge BFCRS +1.30 (0.22–2.38). Adjusted for age, recorded sex, categorical evaluation year, and institution. |
| | | (*b*) Report category boundaries when continuous variables were categorized | Methods, p. 4; Tables 1 and 2 | CGI-I 1–2 (“much or very much improved”) combined for descriptive summary only; BFCRS sign presence threshold graded score ≥1. Evaluation year entered by calendar year (2018–2024; Table 1). |
| | | (*c*) If relevant, consider translating estimates of relative risk into absolute risk for a meaningful time period | Results, pp. 6–7; Figure 2 | Absolute proportions reported for each group (e.g., 85.9% vs 84.8% much/very much improved) and sign differences expressed in percentage points (impulsivity +17.8; combativeness +17.6). |
| **Other analyses** | | | | |
| Other analyses | 17 | Report other analyses done—eg analyses of subgroups and interactions, and sensitivity analyses | Results, pp. 6–7; Supplemental Tables S3, S5, S6 | Psychomotor domain analyses (Supplemental Table S3). CGI-I sensitivity analyses: alternative NDC definitions, delirium exclusion, BFCRS-adjusted subset, leave-one-institution-out, three-institution exclusion OR 0.87 (0.50–1.51), threshold models (Supplemental Table S5). LOS three-institution exclusion ratio 0.84 (0.62–1.13) and peak-dose influence analysis (Supplemental Table S6). |
| **Discussion** | | | | |
| Key results | 18 | Summarise key results with reference to study objectives | Discussion, first paragraph, p. 7 | “In this eight-center cohort of 469 youth hospitalized with catatonia, treatment and clinical improvement were similar between youth with and without NDC, whereas presenting catatonia signs differed.” |

| | Item No. | Recommendation | Location in manuscript | Relevant text from manuscript |
|---|---|---|---|---|
| Limitations | 19 | Discuss limitations of the study, taking into account sources of potential bias or imprecision. Discuss both direction and magnitude of any potential bias | Discussion, Limitations paragraph, p. 9 | Retrospective documentation; single-rater CGI-I without interrater reliability; BFCRS not validated in NDC and baseline behaviors possibly recorded as signs (may overstate sign differences); unrecognized signs and undocumented NDC bias toward the null; partial BFCRS availability varying by site; residual confounding; out-of-system readmissions not captured; possible residual overlap with prior publications. |
| Interpretation | 20 | Give a cautious overall interpretation of results considering objectives, limitations, multiplicity of analyses, results from similar studies, and other relevant evidence | Discussion, pp. 7–9 | Results interpreted against the prior two-center study (partly overlapping) and outpatient dose literature; LOS difference described as attenuated after institution exclusion and not equivalent to faster recovery; discharge BFCRS difference not significant after Holm correction; study cannot determine why ECT was or was not administered. |
| Generalisability | 21 | Discuss the generalisability (external validity) of the study results | Discussion, Limitations, p. 9 | “Findings from academic inpatient centers that excluded outpatient-diagnosed catatonia may not generalize to community or outpatient settings.” |
| **Other information** | | | | |
| Funding | 22 | Give the source of funding and the role of the funders for the present study and, if applicable, for the original study on which the present article is based | Title page | “This study received no external funding.” |

*Give information separately for exposed and unexposed groups in cohort studies. **Note:** An Explanation and Elaboration article discusses each checklist item and gives methodological background and published examples of transparent reporting. The STROBE checklist is best used in conjunction with this article (freely available on the Web sites of PLoS Medicine, Annals of Internal Medicine, and Epidemiology). Information on the STROBE Initiative is available at www.strobe-statement.org.
